# Chronic Disease Vulnerability among Adults in Bangladesh: A Bayesian Approach Integrating Disease Burden and Diagnostic Awareness

**DOI:** 10.64898/2026.12.09.26370106

**Authors:** Mirajul Islam, Nasrin Sultana, Kanchan Kumar Sen

## Abstract

Non-communicable diseases (NCDs), especially hypertension and diabetes, are a major public health concern in Bangladesh. A considerable number of individuals with these conditions remain undiagnosed in this country, which may delay appropriate care and heighten the risk of adverse health outcomes. So, evaluating chronic disease vulnerability should account not only for the presence of disease but also for whether the condition has been diagnosed. Existing research has largely investigated hypertension and diabetes independently or emphasized disease prevalence, with limited attention to jointly capturing disease status and diagnosis in a unified measure. To fulfill this gap, We proposed a Chronic Disease Vulnerability Index (CDVI) that integrates hypertension, diabetes, and their diagnosis status to categorize individuals according to different levels of vulnerability. To find CDVI risk factors from nationally representative data from the Bangladesh Demographic and Health Survey (BDHS) 2022, we applied a multilevel multinomial Bayesian logistic regression model incorporating random effects at the cluster-level. This approach accounts for the hierarchical structure of the survey data while assessing associations between socio-demographic characteristics and CDVI categories. Study results show that moderate CDVI was associated with place of residence, administrative division, sex, age, and BMI, while high CDVI was additionally associated with respondents’ educational attainment and wealth index. Residence, division, sex, age, and BMI emerged as common factors associated with both moderate and high CDVI relative to the reference category (no hypertension or diabetes).

## Introduction

Chronic non-communicable diseases (NCDs) are the leading cause of morbidity, disability, and premature mortality worldwide, imposing a substantial health and economic burden on individuals, healthcare systems, and societies [1]. Among these, hypertension and diabetes are the most prevalent cardiometabolic disorders and the major risk factors for cardiovascular disease (CVD), which remains the leading cause of death globally [2]. These conditions frequently coexist because they share common biological and behavioral risk factors. Their coexistence markedly increases the risk of cardiovascular disease, chronic kidney disease, stroke, and other adverse health outcomes [3, 4]. Moreover, hypertension and diabetes exhibit a bidirectional relationship, with each condition being more prevalent among individuals with the other [5]. Hypertension affects approximately 50%–80% of individuals with type 2 diabetes, which accounts for more than 90% of the diabetes population, compared with approximately 30% of individuals with type 1 diabetes who develop hypertension [6, 7]. Despite their growing burden, a substantial proportion of adults with hypertension and diabetes worldwide remain unaware of their condition, limiting opportunities for timely treatment and effective disease management [8]. This challenge is particularly pronounced in South Asia, where low awareness, delayed diagnosis, and suboptimal access to preventive healthcare contribute to a high burden of undiagnosed chronic disease [9]. As a result, understanding both the occurrence of these conditions and the level of disease awareness is essential for accurately assessing the burden of non-communicable diseases and identifying populations requiring targeted screening, early diagnosis, and effective prevention and control strategies, particularly in low- and middle-income countries.

In low and middle-income countries, including Bangladesh, the burden of hypertension and diabetes has increased rapidly over the past two decades due to the aging of the population, urbanization, lifestyle changes and the increasing prevalence of obesity [10–13]. Despite improvements in health services, a considerable proportion of affected individuals remain unaware of their condition. Undiagnosed hypertension and diabetes delay timely treatment, increase the likelihood of preventable complications, and impose substantial economic and social burdens on individuals and healthcare systems [14–16].

Most epidemiological studies investigate hypertension and diabetes separately [17–20] or focus only on disease prevalence [21–24]. Several studies have investigated the association between these two conditions, their bidirectional relationship, strategies for managing their coexistence, and their joint trends over time [25, 26]. Such approaches overlook the combined impact of multiple chronic conditions and fail to distinguish between diagnosed and undiagnosed disease. From a public health perspective, disease awareness is a critical determinant of healthcare utilization, treatment initiation, and long-term disease control. Individuals with undiagnosed disease often represent a hidden high-risk population because they are less likely to receive appropriate clinical management despite having similar or greater biological risk than those who have already been diagnosed.

To better capture the extent of chronic disease burden and unmet healthcare needs, we developed a Chronic Disease Vulnerability Index (CDVI) by jointly considering the presence of hypertension and diabetes together with their diagnosis status. The CDVI classifies individuals into four mutually exclusive vulnerability groups (details in the next section). These groups reflect increasing levels of chronic disease burden and unmet healthcare care needs, providing a simple, clinically meaningful, and policy-relevant measure to identify vulnerable populations and inform targeted disease and screening strategies. Individuals with both chronic diseases, particularly those with at least one undiagnosed condition, represent the most vulnerable group.

Using nationally representative data from the Bangladesh Demographic and Health Survey (BDHS) 2022, this study aims to identify the socio-demographic, geographic, and nutritional determinants of chronic disease vulnerability. We employed a Bayesian multilevel multinomial logistic regression model to examine the associations between socio-demographic characteristics and different levels of chronic disease vulnerability relative to individuals without hypertension or diabetes. The Bayesian framework provides full posterior inference and robust uncertainty quantification, while the multilevel structure accounts for the hierarchical cluster sampling design of the BDHS through cluster-specific random effects, capturing within-cluster correlation and unobserved heterogeneity. This paper is structured as follows. Section 2 describes the data, variables, and the specification of the multilevel multinomial modeling framework, including model formulation and inference procedures. Section 3 presents the results. Section 4 provides a detailed discussion of the methodology, study findings, and limitations.

## Materials and methods

### Data source

This study used nationally representative secondary data from the 2022 Bangladesh Demographic and Health Survey (BDHS), conducted by Mitra and Associates under the supervision of the National Institute of Population Research and Training (NIPORT), with technical and financial support from the United States Agency for International Development (USAID) and ICF International. The BDHS used a stratified two-stage cluster sampling design. In the first stage, 675 enumeration areas (EAs) (237 urban and 438 rural) were selected using probability proportional to size. In the second stage, an average of 45 households per EA was selected by systematic random sampling to produce nationally representative estimates in the eight administrative divisions and by urban–rural residence. A subsample of households was selected for biomarker measurements, including blood pressure and fasting blood glucose among adults 18 years and older, which formed the basis for the identification of hypertension and diabetes in this study. Detailed information on survey design, sampling procedures, and data collection is available in the BDHS 2022 report and on the DHS Program website (https://dhsprogram.com/data/). The participant flow diagram (Figure 1) illustrates the selection process, including eligibility criteria, exclusions, and the final analytical sample.

**Fig 1.**
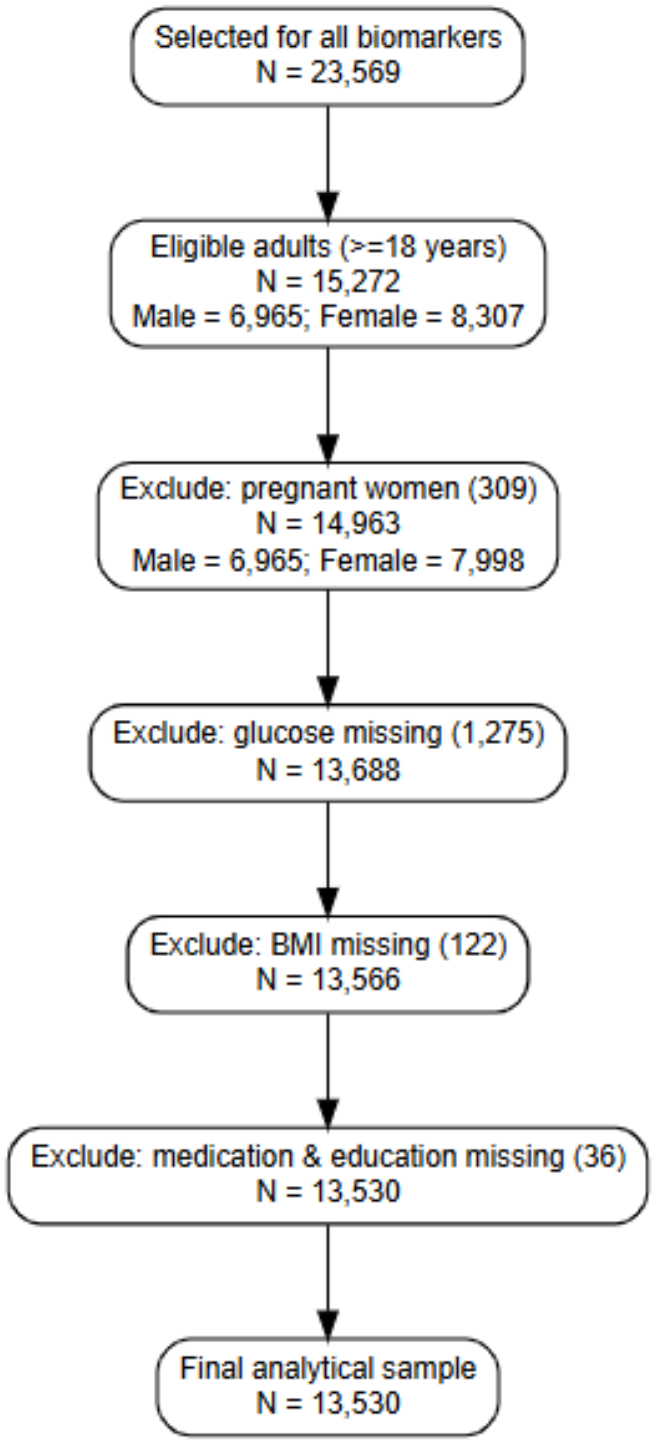
Flowchart illustrating the selection process

### Outcome variable

The Chronic Disease Vulnerability Index (CDVI) was developed by jointly considering the presence of hypertension and diabetes together with their diagnosis status. Adults were classified into four mutually exclusive categories representing increasing levels of chronic disease vulnerability (Table 1). The CDVI reflects increasing levels of chronic disease vulnerability by integrating disease burden and diagnosis status. Higher categories indicate greater vulnerability arising from multimorbidity, undiagnosed disease, or both, making the index useful for identifying populations requiring targeted screening and integrated disease management.

**Table 1.**
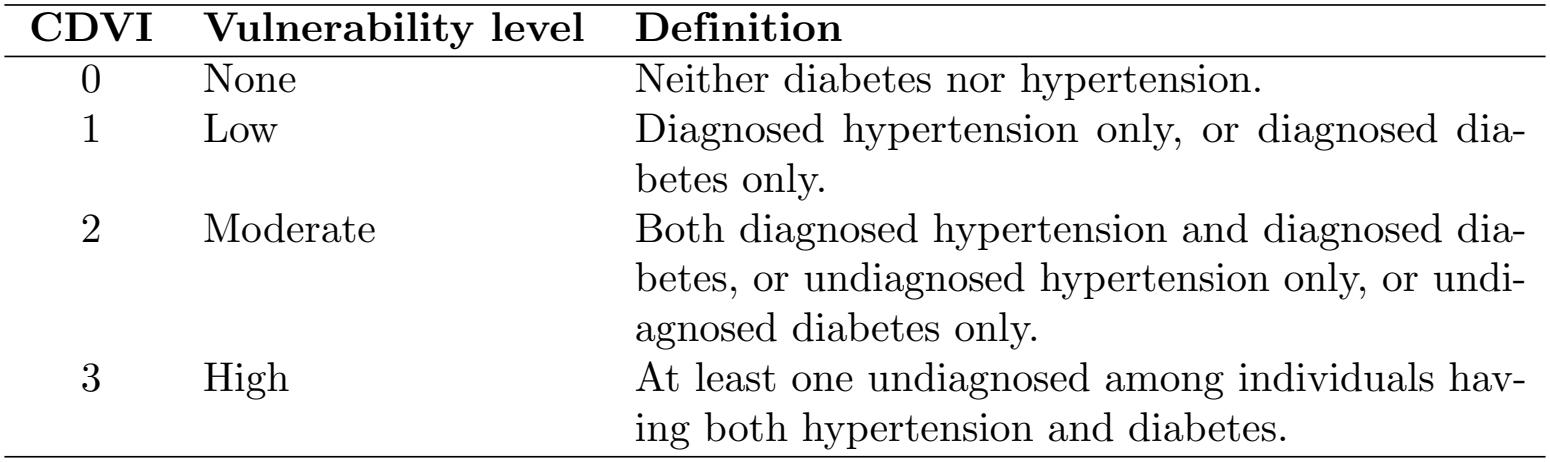
Classification of the Chronic Disease Vulnerability Index (CDVI).

### Covariates

To examine the prevalence and determinants of the newly constructed chronic disease vulnerability index (CDVI), which jointly captures the disease and diagnosis status of the chronic disease outcomes, we considered a range of covariates at the individual, household, and community levels. Individual characteristics include age (categorized as 18–34, 35–44, 45-54 and ≥55 years), sex, marital status (ever married or never married), and educational attainment (no formal education, primary, secondary, higher). Body mass index (BMI) was classified according to the Asian-specific cut-offs: underweight (*<* 18.5 kg/m^2^), normal weight (18.5–22.9 kg/m^2^), overweight (23.0–27.4 kg/m^2^), and obese (*≥* 27.5 kg/m^2^). Following [27], obesity was defined using the Asian BMI threshold of *≥* 27.5, kg*/*m^2^, reflecting increased cardiometabolic risk at lower BMI levels.

Household and community level factors include socioeconomic status (measured using the wealth index), place of residence (urban or rural), and geographic location (administrative division).

This study aimed to estimate covariate associations with CDVI rather than design-based prevalence; therefore, we used a model-based approach incorporating the survey stratification variable to account for sampling-design differences.

### Bayesian Multilevel Multinomial Logistic Regression Model

We apply the Bayesian framework to get full posterior distributions for parameter estimation and quantify uncertainty through credible intervals. This approach allows flexible specification of hierarchical random effects to account for clustering and unobserved heterogeneity among BDHS enumeration areas.

#### Likelihood

Let *Y*_*ij*_ ∈ {0, 1, 2, 3} denote the CDVI category for the *i*th individual (*i* = 1, …, *n*_*j*_) in the *j*th cluster (*j* = 1, …, *J*) and *u*_*j*_ is the cluster-specific random intercept accounting for within-cluster correlation among individuals residing in the same sampling cluster. Also, let *π*_*ijk*_ = *P* (*Y*_*ij*_ = *k*|*u*_*j*_), *k* = 0, 1, 2, 3 denote the conditional probability that the *i*th individual in the *j*th cluster belongs to the *k*th CDVI category. Using the none CDVI category (*k* = 0) as the reference category, the multilevel multinomial logistic regression model is specified as

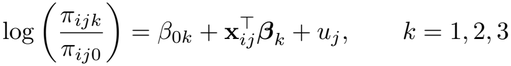

where *β*_0*k*_ is the category-specific intercept, **x**_*ij*_ = (*x*_*ij*1_, *x*_*ij*2_, …, *x*_*ijp*_)^⊤^ is the vector of explanatory variables, ***β***_*k*_ = (*β*_1*k*_, *β*_2*k*_, …, *β*_*pk*_)^⊤^ is the vector of regression coefficients corresponding to category *k*.

The multinomial probabilities can be written as,

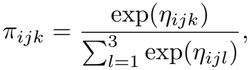

where *η*_*ij*0_ = 0, and 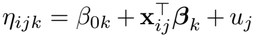, *k* = 1, 2, 3. We assume the distribution of cluster-level random effects as,

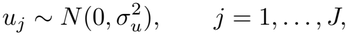

where 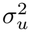 denotes the between-cluster variance. Conditional on the random effects, the response follows a multinomial distribution

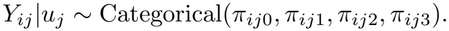

Consequently, the complete data-likelihood function is

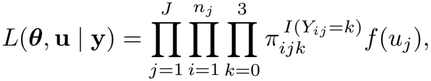

where *I*(*·*) denotes the indicator function.

#### Prior Distributions

In Bayesian analysis, the specification of prior distributions is a fundamental component of the modeling process because it represents the uncertainty about the model parameters before the observed data are incorporated. As there is limited prior evidence for the parameters considered in this study, weakly informative priors were adopted to allow the data to primarily drive the posterior inference. Specifically, for each outcome category (*k* = 1, 2, 3), the regression coefficients were assigned independent multivariate normal priors, ***β***_*k*_ ~ *N* (**0**, Σ_*β*_), where Σ_*β*_ is a diagonal covariance matrix representing prior uncertainty. The standard deviation of the cluster-level random effects was assigned a weakly informative half-Student-(t) prior [28]. These prior specifications provide regularization while remaining sufficiently diffuse to allow the observed data to dominate the posterior estimates.

#### Posterior Distribution

The joint posterior distribution is

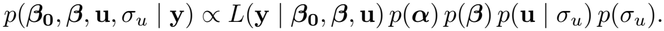

Posterior inference was performed using Hamiltonian Monte Carlo (HMC) with the No-U-Turn Sampler (NUTS) [29] implemented in Rstan (version 2.32.6) [30].

## Results

The distributions of CDVI by socio-demographic characteristics are presented in Table 2. Approximately 32% of individuals had some level of chronic disease vulnerability (CDVI), comprising 6% in the low, 21% in the moderate, and 5% in the high vulnerability categories. Across all socio-demographic groups, the prevalence of moderate CDVI (both diagnosed hypertension and diagnosed diabetes, or undiagnosed hypertension only, or undiagnosed diabetes only) was consistently higher than that of low CDVI (diagnosed hypertension only or diagnosed diabetes only) and high CDVI (at least one undiagnosed among individuals having both hypertension and diabetes). The highest prevalence of low CDVI was observed in Sylhet (7.0%), while Chattogram had the highest prevalence of high CDVI (5.4%). Compared to males, females showed a higher prevalence at all levels of vulnerability to chronic diseases, including low, moderate, and high CDVI. A clear increasing trend in the prevalence of low, moderate, and high CDVI was observed across successive age groups. Individuals with no formal education, those belonging to the richest wealth group, and married adults consistently exhibited a higher prevalence of CDVI across all vulnerability levels (low, moderate, and high) compared with individuals with any educational attainment, those from poor or middle wealth groups, and unmarried adults, respectively. A clear increasing trend in the prevalence of all CDVI categories was observed with increasing BMI, with the lowest prevalence among underweight individuals and the highest among those who were obese. Substantial geographic variation was observed in both the prevalence and unawareness of diabetes and hypertension across the eight divisions of Bangladesh (see Figure 2). Diabetes prevalence was highest in Dhaka (14.7%), whereas hypertension prevalence was highest in Rangpur (17.3%). The color gradient further indicated considerable variation in disease unawareness across divisions, suggesting important geographic disparities in disease detection. Before fitting the model, the multicollinearity among explanatory variables was assessed using the generalized variance inflation factor (GVIF). All covariates had GVIF values below 2, indicating minimal collinearity and no evidence of problematic multicollinearity. Given the ordered nature of the CDVI categories, we initially considered a Bayesian proportional-odds cumulative logit model. However, the proportional-odds assumption was violated (see Supplementary Table S1), indicating that the effects of covariates were not constant across the cumulative CDVI thresholds. We therefore considered a non-proportional cumulative logit model, which allows category-specific regression effects. Although this model relaxes the proportionality constraint, the CDVI categories represent clinically distinct combinations of disease burden and diagnosis status rather than successive stages of a single underlying process. Consequently, a Bayesian multilevel multinomial logistic regression model was preferred because it does not require the proportional-odds assumption and permits covariate effects to vary freely across CDVI categories. The model also incorporates cluster-specific random effects to account for unobserved heterogeneity and within-cluster correlation arising from the BDHS sampling design. The adjusted results including the posterior mean, standard deviation (SD) with 95% credible interval (CI) obtained from fitting the Bayesian multilevel multinomial logistic regression model taking into account the cluster effects are presented in Table 3. The adjusted analysis showed that, compared with rural residents, urban residents had higher odds of belonging to each vulnerable CDVI category (low (*OR* = exp(.23) = 1.26), moderate (*OR* = 1.27), and high (*OR* = 1.62)) relative to the healthy (none) category. Compared with adults living in Dhaka, those residing in Barishal had lower odds of moderate and high CDVI relative to the healthy category. In contrast, adults in Sylhet had higher odds of low CDVI (i.e., one diagnosed chronic disease) relative to the healthy category than those in Dhaka.

**Table 2.**
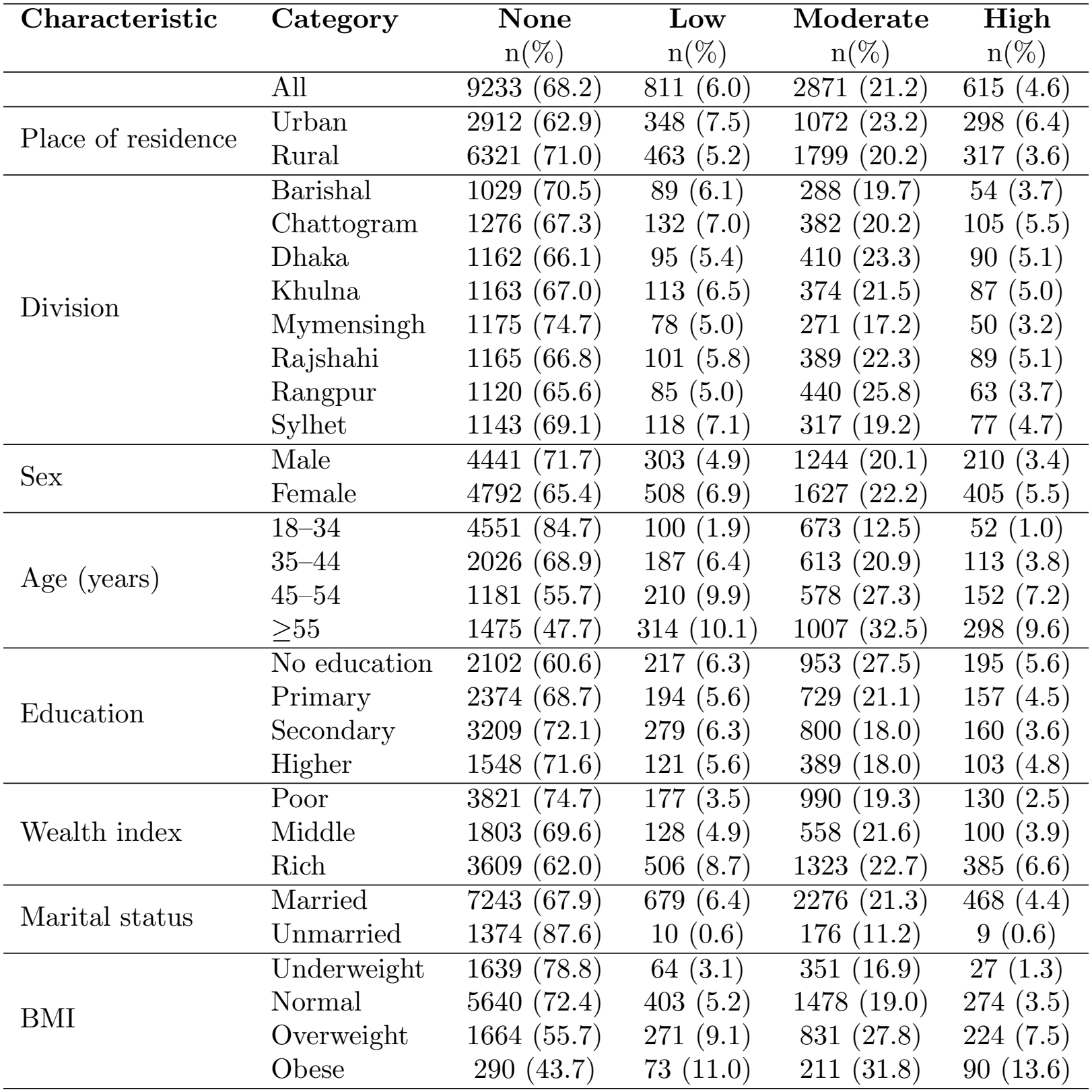
Distribution (unweighted) of the Chronic Disease Vulnerability Index (CDVI) across selected socio-demographic characteristics, BDHS 2022.

| **Characteristic** | **Category** | **None** | **Low** | **Moderate** | **High** |
|  |  | n(%) | n(%) | n(%) | n(%) |
|---|---|---|---|---|---|
|  | All | 9233 (68.2) | 811 (6.0) | 2871 (21.2) | 615 (4.6) |
| Place of residence | Urban | 2912 (62.9) | 348 (7.5) | 1072 (23.2) | 298 (6.4) |
|  | Rural | 6321 (71.0) | 463 (5.2) | 1799 (20.2) | 317 (3.6) |
| Division | Barishal | 1029 (70.5) | 89 (6.1) | 288 (19.7) | 54 (3.7) |
|  | Chattogram | 1276 (67.3) | 132 (7.0) | 382 (20.2) | 105 (5.5) |
|  | Dhaka | 1162 (66.1) | 95 (5.4) | 410 (23.3) | 90 (5.1) |
|  | Khulna | 1163 (67.0) | 113 (6.5) | 374 (21.5) | 87 (5.0) |
|  | Mymensingh | 1175 (74.7) | 78 (5.0) | 271 (17.2) | 50 (3.2) |
|  | Rajshahi | 1165 (66.8) | 101 (5.8) | 389 (22.3) | 89 (5.1) |
|  | Rangpur | 1120 (65.6) | 85 (5.0) | 440 (25.8) | 63 (3.7) |
|  | Sylhet | 1143 (69.1) | 118 (7.1) | 317 (19.2) | 77 (4.7) |
| Sex | Male | 4441 (71.7) | 303 (4.9) | 1244 (20.1) | 210 (3.4) |
|  | Female | 4792 (65.4) | 508 (6.9) | 1627 (22.2) | 405 (5.5) |
| Age (years) | 18–34 | 4551 (84.7) | 100 (1.9) | 673 (12.5) | 52 (1.0) |
|  | 35–44 | 2026 (68.9) | 187 (6.4) | 613 (20.9) | 113 (3.8) |
|  | 45–54 | 1181 (55.7) | 210 (9.9) | 578 (27.3) | 152 (7.2) |
|  | ≥55 | 1475 (47.7) | 314 (10.1) | 1007 (32.5) | 298 (9.6) |
| Education | No education | 2102 (60.6) | 217 (6.3) | 953 (27.5) | 195 (5.6) |
|  | Primary | 2374 (68.7) | 194 (5.6) | 729 (21.1) | 157 (4.5) |
|  | Secondary | 3209 (72.1) | 279 (6.3) | 800 (18.0) | 160 (3.6) |
|  | Higher | 1548 (71.6) | 121 (5.6) | 389 (18.0) | 103 (4.8) |
| Wealth index | Poor | 3821 (74.7) | 177 (3.5) | 990 (19.3) | 130 (2.5) |
|  | Middle | 1803 (69.6) | 128 (4.9) | 558 (21.6) | 100 (3.9) |
|  | Rich | 3609 (62.0) | 506 (8.7) | 1323 (22.7) | 385 (6.6) |
| Marital status | Married | 7243 (67.9) | 679 (6.4) | 2276 (21.3) | 468 (4.4) |
|  | Unmarried | 1374 (87.6) | 10 (0.6) | 176 (11.2) | 9 (0.6) |
| BMI | Underweight | 1639 (78.8) | 64 (3.1) | 351 (16.9) | 27 (1.3) |
|  | Normal | 5640 (72.4) | 403 (5.2) | 1478 (19.0) | 274 (3.5) |
|  | Overweight | 1664 (55.7) | 271 (9.1) | 831 (27.8) | 224 (7.5) |
|  | Obese | 290 (43.7) | 73 (11.0) | 211 (31.8) | 90 (13.6) |

**Table 3.** Posterior estimates with 95% credible intervals (CI) of the parameters obtained fitting Bayesian multilevel multinomial logit model.

| **Characteristic** | **Category** | **Low vs. None** |  | **Moderate vs. None** |  | **High vs. None** |  |
|  |  | Est. (SD) | 95% CI | Est. (SD) | 95% CI | Est. (SD) | 95% CI |
|---|---|---|---|---|---|---|---|
| Intercept |  | -5.76(0.34) | (-6.45, -5.15) | -2.00(0.14) | (-2.28, -1.75) | -5.67(0.38) | (-6.49, -4.93) |
| Place of residence | Urban | 0.23(0.09) | (0.06, 0.41) | 0.24(.06) | (0.13, 0.36) | 0.48(0.10) | (0.28, 0.67) |
|  | Rural (ref) | – | – | – | – | – | – |
| Division | Barishal | 0.08(0.17) | (-0.23, 0.42) | -0.25 (0.11) | (-0.46, -0.04) | -0.41(0.19) | (-0.77, -0.01) |
|  | Chattogram | 0.29(0.16) | (-0.02, 0.61) | -0.17(0.10) | (-0.37, 0.02) | 0.12(0.17) | (-0.20, 0.44) |
|  | Dhaka (ref) | – | – | – | – | – | – |
|  | Khulna | 0.03 (0.16) | (-0.28, 0.34) | -0.17(0.10) | (-0.37, 0.02) | -0.19(0.17) | (-0.54, 0.15) |
|  | Mymensingh | -0.01(0.18) | (-0.37, 0.34) | -0.38(0.11) | (-0.60, -0.17) | -0.35(0.20) | (-0.70, 0.06) |
|  | Rajshahi | 0.01(0.16) | (-0.28, 0.32) | -0.14(0.10) | (-0.35, 0.04) | -0.09(0.18) | (-0.43, 0.25) |
|  | Rangpur | 0.03(0.18) | (-0.32, 0.39) | 0.13(0.10) | (-0.08, 0.33) | -0.21(0.19) | (-0.61, 0.17) |
|  | Sylhet | 0.51(0.16) | (0.21, 0.82) | -0.10(0.11) | (-0.33, 0.11) | 0.20(0.17) | (-0.14, 0.52) |
| Sex | Male | -0.58(0.08) | (-0.75, -0.42) | -0.22(0.05) | (-0.31,-0.13) | -0.69 (0.10) | (-0.88, -0.50) |
|  | Female (ref) | – | – | – | – | – | – |
| Age (years) | 18-34 (ref) | – | – | – | – | – | – |
|  | 35-44 | 1.37(0.14) | (1.11, 1.64) | 0.69(0.07) | (0.56, 0.83) | 1.53(0.18) | (1.20, 1.89) |
|  | 45-54 | 2.24(0.14) | (1.96, 2.54) | 1.26(0.08) | (1.11, 1.42) | 2.60(0.18) | (2.27, 2.96) |
|  | ≥55 | 2.72(0.14) | (2.47, 3.01) | 1.76(0.08) | (1.61, 1.91) | 3.45(0.18) | (3.13, 3.80) |
| Education | No education (ref) | – | – | – | – | – | – |
|  | Primary | 0.24(0.11) | (0.02, 0.46) | -0.02(0.06) | (-0.14, 0.10) | 0.20(0.13) | (-0.05, 0.45) |
|  | Secondary | 0.55(0.11) | (0.34, 0.79) | -0.05(0.07) | (-0.18, 0.08) | 0.23(0.14) | (-0.04, 0.49) |
|  | Higher | 0.48(0.15) | (0.18, 0.79) | -0.07(0.09) | (-0.24, 0.10) | 0.51(0.17) | (0.17, 0.83) |
| Wealth index | Poor | -0.29(0.12) | (-0.52, -0.06) | -0.09(0.06) | (-0.22, 0.04) | -0.25(0.15) | (-0.53, 0.04) |
|  | Middle (ref) | – | – | – | – | – | – |
|  | Rich | 0.51(0.11) | (0.30, 0.73) | 0.09(0.07) | (-0.04, 0.23) | 0.35(0.12) | (0.12, 0.60) |
| Marital status | Married | 1.24(0.32) | (0.67, 1.90) | 0.01(0.10) | (-0.18, 0.20) | 0.60(0.35) | (-0.04, 1.35) |
|  | Unmarried (ref) | – | – | – | – | – | – |
| BMI | Underweight | -0.59(0.14) | (-0.88, -0.33) | -0.29(0.07) | (-0.43, -0.16) | -1.18(0.21) | (-1.60, -0.77) |
|  | Normal weight (ref) | – | – | – | – | – | – |
|  | Overweight | 0.67(0.09) | (0.50, 0.85) | 0.67(0.06) | (0.56,0.78) | 0.93(0.10) | (0.74, 1.15) |
|  | Obese | 1.00(0.16) | (0.68, 1.29) | 1.06(0.11) | (0.86, 1.28) | 1.70(0.15) | (1.41, 1.98) |
| Random effects | SD | 0.38(0.03) (0.31, 0.45) |  |  |  |  |  |

*Notes:* Est.= Estimate, SD = Standard deviation, CDVI = Chronic disease vulnerability index, vs. = Versus

**Fig 2.**
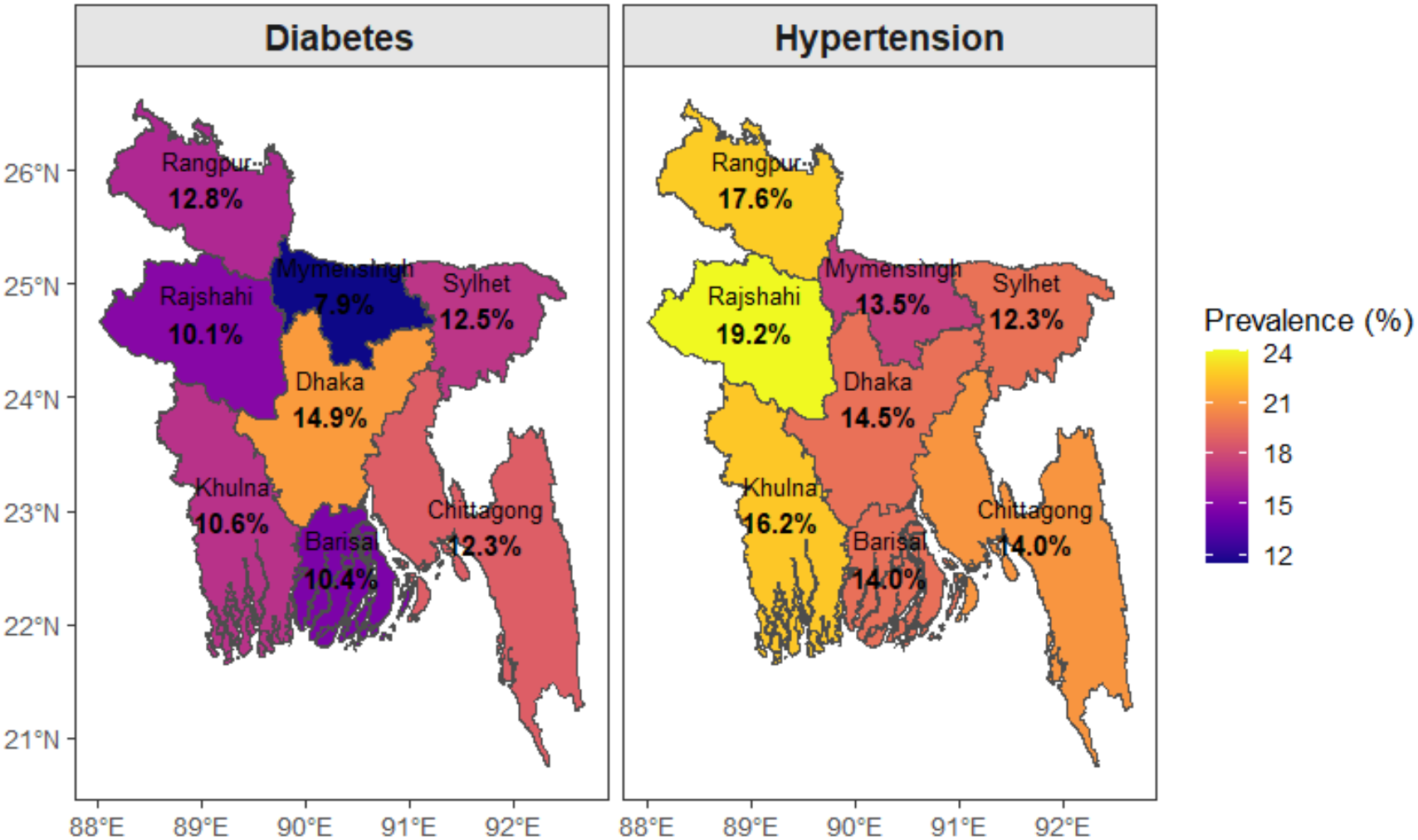
Division-wise prevalence (fill) and unawareness (labels) of diabetes and hypertension among adults in Bangladesh

Compared with females, males had lower odds of belonging to all three vulnerable CDVI categories relative to the healthy category. This indicates a consistently higher likelihood of vulnerability to chronic disease among females than among males at all levels of CDVI. Compared to young adults aged 18 to 34 years, the odds of belonging to each vulnerable CDVI category increased progressively with age, relative to the healthy category. Although individuals with primary, secondary, and higher education had higher odds of low CDVI relative to the healthy category compared to those without formal education, the association differed for high vulnerability. In particular, people with higher education had a higher odds of high CDVI relative to the healthy category. Compared with individuals from middle-income households, those from poor households showed no substantial differences in the odds of moderate and high CDVI, although a difference was observed for low CDVI. In contrast,individuals from rich households had significantly higher odds of belonging to low and high vulnerable CDVI categories relative to the healthy category. Married adults have been found to have higher odds of low CDVI relative to the healthy category than unmarried adults.

Compared with individuals with normal BMI, underweight individuals had lower odds of belonging to any vulnerable CDVI category. In contrast, overweight and obese individuals had consistently higher odds of all three vulnerable CDVI categories relative to the healthy category. Moreover, the associations were stronger among obese than overweight individuals, particularly for moderate and high CDVI. The non-overlapping 95% credible intervals for the posterior estimates of moderate (95% CI: (0.56, 0.78) vs (0.86, 1.28)) and high CDVI (95% CI:(0.74, 1.15) vs (1.41, 1.98)) between the overweight and obese groups provide evidence that the magnitude of these associations differs between the two BMI categories, with obesity being more strongly associated with advanced chronic disease vulnerability.

The posterior mean of the standard deviation of the cluster-level random effects was 0.38 (95% CI: 0.31–0.45), indicating meaningful between-cluster heterogeneity in CDVI. This finding supports the inclusion of cluster-specific random effects to account for the hierarchical structure of the BDHS data and unobserved differences across clusters. Sensitivity analyses using alternative prior specifications produced highly comparable estimates across all fixed effects, suggesting that the main findings were robust to reasonable changes in prior dispersion. We examined the robustness of the model to alternative prior specifications using a prior sensitivity analysis (Supplementary Table). The estimates were found to be similar across alternative prior settings, suggesting that the findings were robust to reasonable changes in prior dispersion.

## Discussion

There are several studies in the literature on chronic disease status and their diagnosis status separately. However, to our knowledge, no study has yet considered both disease status and diagnosis status together. To address this research gap, our study attempted to create a vulnerability index, called chronic disease vulnerability index (CDVI) which takes into account both the disease and the diagnosis status. We considered two chronic diseases: hypertension, and diabetes. The main objective of this study was to identify the socio-demographic, geographic, and nutritional determinants of CDVI using nationally representative data from the Bangladesh Demographic and Health Survey (BDHS) 2022. As the categorical response variable, CDVI, is a combination of disease and diagnosis status, order of the categories is not intrinsic. Accordingly, we applied a multinomial logistic regression model in Bayesian framework to examine the associations between socio-demographic characteristics and different levels of CDVI relative to individuals without hypertension and diabetes. In addition, a shared random effect was included in the model for all categories of CDVI to account for the unobserved heterogeneity due to the clusters in BDHS data. We set non informative priors for the parameters of our model. Later, the sensitivity analysis was conducted by changing prior specification and hyper parameters which confirmed the robustness of our findings.

The findings of Bayesian multinomial multilevel logistic regression analysis indicate that all the factors considered in the study were associated with low CDVI as the corresponding 95% credible intervals excluded zero. However, moderate CDVI was associated with a subset of these factors: place of residence, division, sex, age, and BMI of respondents, and high CDVI was associated with the same subset as moderate CDVI plus two additional factors: education and wealth index. Thus, place of residence, division, sex, age, and BMI of respondents were found to be the common factors associated with different levels of CDVI relative to baseline category (none: neither hypertension nor diabetes) of CDVI. Among these, age showed the strongest association with CDVI, particularly older age was strongly associated with low, moderate, and high CDVI relative to having no CDVI. The larger magnitude of the association among the older age groups at each level of CDVI indicates that vulnerability to chronic diseases increased substantially with the increase in age. Urban residence, female and overweight or obesity were associated with higher odds of low, moderate and high CDVI relative to no CDVI. Compared to individuals without formal education, those with any formal education had higher odds of low CDVI, although the pattern differed for high CDVI. This suggests that formal education at any level is associated with higher odds of low CDVI, whereas high CDVI is more prevalent among adults with higher education. Married respondents also had higher odds of low CDVI relative to no CDVI.

In Bangladesh, higher CDVI among urban, wealthier, and more educated populations may reflect sedentary lifestyles, energy-dense diets, and less physical activity. These findings highlight the need for integrated NCD prevention strategies targeting shared risk factors and high-risk groups. Dietary management is also essential to prevent and manage hypertension, and diabetes, which contribute to the development and progression of chronic kidney disease (CKD) [2].

Sex-stratified models were fitted separately for males and females (Supplementary Materials). Some associations observed in the overall analysis were no longer evident in sex-specific analyses, while others emerged only within particular subgroups. For example, urban residence was positively associated with low CDVI in the overall analysis but showed no clear association among males.Similarly, compared with adults from middle-income households, those from rich households had higher odds of high CDVI in the overall analysis and among males, but this association was not evident among females.

This study has some limitations too. First, the cross-sectional design of the BDHS data limits causal inference. Therefore, the findings should be interpreted as associations rather than causal effects of the explanatory variables on CDVI categories. Second, reliance on self-reported information for some variables may introduce recall or reporting bias. Third, disease ascertainment based on biomarkers and self-reported diagnosis or medication use may be influenced by healthcare access and awareness, potentially leading to differences in disease classification. Fourth, the Bayesian multilevel model with shared random effects assumes equal cluster-level variability across CDVI categories. Future research could extend this framework by incorporating spatial effects to better capture geographic heterogeneity and improve its policy relevance. Longitudinal studies can also be used to investigate temporal relationships and provide stronger evidence regarding potential causal pathways. Despite these limitations, this study provides valuable insights into chronic disease vulnerability in Bangladesh.

## Data Availability

This dataset is publicly available at the Website of Demographic and Health Survey (https://www.dhsprogram.com/data/dataset/Bangladesh_Standard-DHS_2022.cfm?flag=0).

## Supporting information

**S1 Table**. The proportionality assumption was checked and presented in Table **??**.

**S2 and S3 Tables**. Sex stratified analysis is presented in these Tables.

**S4 Table**. We considered narrower and wider priors to assess the sensitivity of the posterior estimates to prior specification. The posterior estimates for selected severe CDVI covariates in alternative priors are compared with those in our (primary) prior.

## Acknowledgments

We would like to thank the Bangladesh Demographic and Health Survey (BDHS) program for providing access to the data used in this study.

## Notes

### Competing Interest Statement

The authors have declared no competing interest.

### Author Declarations

The BDHS-2022 was approved by the ICF international, Rockville, MD, USA and Bangladesh medical research council, Dhaka, Bangladesh. This study was implemented under the authority of the National institute of Population Research and Training (NIPORT).

